# Multidimensional health disparities by insurance status among adults in post-conflict Liberia: a cross-sectional study across four counties

**DOI:** 10.64898/2026.12.04.26369656

**Authors:** Olabayo Kehinde Omisore, Benedict Wollor, Vetty Agala, Daprim Ogaji

## Abstract

Liberia is implementing a National Health Insurance (NHI) scheme amid a post-conflict reconstruction context characterized by high out-of-pocket expenditure, constrained health-system capacity, and substantial geographic inequality. Empirical evidence on how insurance coverage relates to multidimensional health outcomes in such settings remains limited. This study quantified disparities between insured and uninsured adults across four counties representing Liberia’s geographic diversity.

A cross-sectional survey was conducted in May 2026 in Montserrado, Margibi, Nimba, and Grand Gedeh counties. Adults aged ≥18 years (n=542; 271 insured, 271 uninsured) were enrolled through stratified purposive sampling at health facilities and community sites. Outcomes were measured with the Patient-Reported Outcomes Measurement Information System (PROMIS) Global Health Scale v1.2 (general health, quality of life, pain), the World Health Organization Disability Assessment Schedule (WHODAS) 2.0 12-item version, and the World Health Organization-Five (WHO-5) Well-Being Index. Social health was measured with the WHODAS 2.0 social items and community-meeting attendance. Groups were compared using t-tests, chi-square tests, and regression models adjusted for age, sex, education, employment, and county.

Compared with insured adults, uninsured adults reported more severe pain (PROMIS, d=0.81), greater difficulty on WHODAS 2.0 functioning and social items (d=1.34 to 1.65) and markedly lower wellbeing (WHO-5, d=3.39); 48.0% of uninsured adults, and no insured adult, scored below the WHO-5 screening cut-off. Community-meeting non-attendance was more common among the uninsured (V=0.42). All these differences were statistically significant (p<0.001) and essentially unchanged after adjustment for socio-demographic factors and county.

Insurance non-coverage is associated with profound, geographically pervasive multidimensional health disadvantage in post-conflict Liberia. The disparities were unusually large for population health research (WHODAS item-level d=1.34 to 1.65; wellbeing d=3.39); the cross-sectional design cannot establish causation. Findings support inclusive NHI design (informal-sector enrollment pathways; integrated mental-health benefits) and prioritization of Nimba and other geographically disadvantaged counties.

## Introduction

Universal health coverage (UHC) has emerged as a central organizing goal of global health policy, codified in Sustainable Development Goal 3.8 and progressively operationalized through national health insurance (NHI) schemes across low- and middle-income countries (LMICs).[1] The empirical case for insurance coverage in LMICs has accumulated substantially over the past decade, with systematic evidence linking coverage to improved access to care, reduced out-of-pocket (OOP) expenditure, and better clinical outcomes.[2–4] However, the bulk of this evidence has been generated in relatively stable middle-income settings; comparatively little is known about how insurance coverage relates to multidimensional health outcomes in post-conflict, low-income reconstruction contexts where health-system capacity is constrained, governance institutions remain fragile, and trust in public services has been eroded by historical state failure.[5]

Liberia is a paradigmatic case for studying this question. The country emerged from two civil wars (1989 to 2003) with comprehensively destroyed health infrastructure, lost a substantial proportion of its trained health workforce, and experienced acute health-system disruption again during the 2014 to 2016 Ebola outbreak.[6,7] Reconstruction efforts have produced incremental gains in service coverage, but OOP expenditure persists at approximately 45% of total current health expenditure (well above the World Health Organization’s 20% catastrophic threshold), and approximately 90% of the adult population remains without formal health insurance.[8,9] The government’s National Health Insurance scheme, designed to address these gaps, faces implementation challenges shared with many post-conflict LMIC NHI initiatives: fragmented financing, limited risk-pooling capacity, weak enrollment of informal-sector workers, and substantial institutional distrust among intended beneficiaries.[10]

Existing research on health disparities in post-conflict settings has focused predominantly on single-domain outcomes, most commonly access to maternal and child health services or self-rated general health.[11,12] Multidimensional outcome measurement, capturing physical health status, functional disability, psychological wellbeing, and social participation simultaneously, has been rare. This single-domain emphasis matters because disadvantage in post-conflict contexts is theorized to operate through compound mechanisms: chronic disease progression without affordable management, psychological stress from chronic financial insecurity, social marginalization from stigma and incapacity, and environmental disease burden generating repeated acute illness.[13] If these mechanisms operate simultaneously, single-domain studies will systematically understate the magnitude of disadvantage faced by uninsured populations.

This study addresses that evidence gap by quantifying multidimensional health disparities between insured and uninsured adults in Liberia using three internationally validated instruments (Patient-Reported Outcomes Measurement Information System [PROMIS] Global Health Scale v1.2, World Health Organization Disability Assessment Schedule [WHODAS] 2.0, and the World Health Organization-Five [WHO-5] Well-Being Index) and a county-stratified design spanning Liberia’s urban core, peri-urban, inland rural, and remote southeast contexts. The objectives were to: (i) compare insured and uninsured adults on physical health status and functional disability; (ii) compare the two groups on social participation; and (iii) compare them on psychological wellbeing, with county-stratified analyses to test whether observed disparities are geographically consistent or concentrated in specific contexts. The findings are intended to inform Liberian NHI design and implementation, and to contribute comparative evidence for other post-conflict LMIC settings pursuing UHC.

## Methods

### Study design and setting

We conducted a cross-sectional comparative survey of adults aged 18 years and older across four Liberian counties. Participants were recruited and data were collected from 4 May 2026 to 31 May 2026. The counties were purposively selected to span Liberia’s principal geographic and socio-economic contexts: Montserrado (urban core, encompassing Monrovia and its peri-urban settlements); Margibi (peri-urban industrial and non-governmental organization (NGO) sector belt); Nimba (inland rural with mining-sector formal employment and substantial agricultural population); and Grand Gedeh (remote southeast, high geographic isolation, limited health-service density). Liberia’s national population is approximately 5.3 million; the four-county sampling frame captures approximately 45% of the national adult population and includes settings ranging from Monrovia to remote communities accessible only by unpaved road during the dry season.

### Participants and sampling

We targeted a balanced sample of 271 insured and 271 uninsured adults using stratified purposive sampling. The target was based on the standard two-proportion formula (α=0.05 two-sided, 80% power) for a conservative difference of 60% vs 47.5% (246 per group), inflated by 10% for non-response; with 271 per group the study could detect a standardized difference of d=0.24 (d=0.30 allowing for a design effect of 1.515, assuming an intraclass correlation of 0.05 and an average cluster size of 11.3). Recruitment occurred at primary and secondary health facilities, community gathering points (markets, community meeting venues), and through community health worker referrals. Inclusion criteria were: age ≥18 years; resident in the target county for ≥6 months; capable of providing informed consent in English, Liberian English, or one of the local languages for which trained interpreters were available. Insurance status was self-reported and verified by inspection of insurance card or enrollment documentation where available. Insurance schemes represented included civil-servant schemes (the largest single category), private employer-based plans, NGO-sector group coverage, and the small number of early NHI pilot enrollees in the study counties.

### Outcome measures

Three internationally validated instruments were administered, supplemented by demographic and contextual items.

PROMIS Global Health Scale v1.2: a 10-item generic health-status instrument capturing self-rated general health (Global01), quality of life (Global02), physical health (Global03), mental health (Global04), social activities, pain intensity (Global05), and fatigue. The scale has demonstrated validity across diverse cultural and linguistic settings.[14] For Global01 and Global02, the coding direction used in this dataset is 1=Excellent to 5=Poor; higher values indicate poorer self-rated status. For pain, this dataset used a condensed 1 to 5 scale where higher values indicate more severe pain.

WHODAS 2.0 (12-item version): the World Health Organization’s Disability Assessment Schedule, covering six functional domains: cognition (concentrating, remembering, problem-solving, learning new tasks), mobility (standing for long periods), self-care (personal care), getting along with people (dealing with strangers, maintaining friendships), life activities (daily household tasks, emotional impact, draining activities), and participation (community activities). Each item is scored 1 (no difficulty) to 5 (extreme difficulty/cannot do); the composite is the arithmetic mean of all 12 items. WHODAS 2.0 is widely used in LMIC settings and has been validated for Liberian and West African contexts.[15]

WHO-5 wellbeing items: five self-report items capturing positive mood, calm, vitality, sleep quality, and engagement over the prior two weeks [16]. Each item used the standard 0 to 5 response scale. No respondent selected 0, an observed distributional result rather than missing data or a coding omission. Items were summed without recoding to give a raw total of 0 to 25, and the percentage score was obtained by multiplying the raw total by 4. The standard WHO-5 cutoff was interpreted only as a screening indicator where supported by the analysis; the WHO-5 is a screening measure and not a diagnosis.

Social participation was captured through self-reported community-meeting attendance categorized as regular, occasional, rare, or never. Demographic variables included age, gender, educational attainment, employment status (formally employed, informally employed, student, unemployed), and county of residence.

### Data collection procedures

The survey instruments were administered face to face by trained interviewers fluent in the local language(s) of each recruitment site, with sessions lasting approximately 35 to 50 minutes. Interviewer training comprised five days of instrument-specific training, role-play sessions, and supervised pilot interviews. Field supervisors conducted real-time quality checks during data collection, and missing or inconsistent information was clarified with participants before each session concluded. Instruments used in local languages were forward- and back-translated, with discrepancies resolved by consensus among bilingual reviewers.

### Statistical analysis

Analyses were conducted in IBM SPSS Statistics v28 and R v4.3. Group comparisons used independent-samples t-tests for continuous outcomes (PROMIS items, WHODAS composite and domain scores, WHO-5 composite and items) with Levene’s test for equality of variances; Welch’s correction was applied where variances differed materially. Categorical outcomes were tested with Pearson chi-square tests with continuity correction for 2×2 tables. Effect sizes were reported as Cohen’s d for continuous comparisons and Cramér’s V for categorical (interpreted as small ≥ 0.10, medium ≥ 0.30, large ≥ 0.50). County-stratified WHO-5 analyses were conducted by computing within-county insured-uninsured composite differences. Statistical significance was set at α=0.05 two-sided. Because insurance status was patterned by socio-economic position, each continuous outcome was also modeled by multivariable linear regression on insurance status adjusted for age, sex, education (none, primary, secondary, tertiary), employment (formal, informal, student, unemployed), and county (fixed effects); heteroskedasticity-robust (HC3) confidence intervals were checked and gave the same inferences. Adjusted estimates are treated as the primary results. High pain (PROMIS Global05 ≥ 4) was modeled by multivariable logistic regression with the same covariates. Poor wellbeing (WHO-5 percentage score below 50) could not be modeled because no insured participant fell below the cut-off (complete separation), so the unadjusted risk difference is reported. Bonferroni-corrected P values are reported for the 12 health outcomes tested. Cohen’s d for composite scores is reported with 95% CIs. Internal consistency was assessed with Cronbach’s α in the pooled sample and within each insurance group. Recruitment-community identifiers were not retained in the analysis dataset, so standard errors do not account for clustering by community. We followed the Strengthening the Reporting of Observational Studies in Epidemiology (STROBE) guidance for cross-sectional studies; the completed checklist is provided as S1 Checklist.

### Ethics statement, informed consent, and community involvement

Ethical approval was granted by the Research Ethics Committee of the University of Port Harcourt (24 December 2024; Ref: UPH/CEREMAD/REC/MM105/030). A letter of local institutional support for data collection in Montserrado, Margibi, Nimba, and Grand Gedeh counties was issued by Hill City University of Science and Technology, Liberia (4 May 2026; Ref: HCUST/LIB/LLIS/08); this letter provided administrative and logistical support and does not constitute a separate ethics approval. Written informed consent was obtained from all participants prior to data collection; for participants with limited literacy, the information was explained orally in their preferred language and verbal consent was obtained in the presence of a literate witness, who signed the consent form on the participant’s behalf. Questionnaires were labeled with alphanumeric identifiers, and the link between identifiers and personal information was kept in a separate password-protected file accessible only to the principal investigator. No identifying data are reported. The study design was informed by preliminary consultations with the Liberian Ministry of Health, the National Health Insurance Authority, and community health worker networks in each study county. There was no direct patient involvement in study conception, but community health workers contributed to instrument piloting and to recruitment-site selection.

## Results

### Participants and demographic characteristics

Of 600 adults approached, 542 (90.3%) enrolled (271 insured, 271 uninsured). Of these, 51.8% were male and the overall mean age was 41.8 years. All participants completed the survey in full. Insurance status was strongly patterned by socio-economic position: insured participants were older (mean 44.6 vs 39.0 years; t=5.49, p<0.001), more educated (68.6% with secondary or tertiary education vs 25.8% among uninsured; Cramér’s V=0.43, p<0.001), and more likely to be formally employed (45.8% vs 10.3%; V=0.40, p<0.001). County distribution did not differ significantly between groups (χ²=3.14, p=0.37), confirming geographic balance across the four study counties. Gender did not differ significantly by insurance status (χ²=0.36, p=0.55). Table 1 presents the full demographic profile.

**Table 1.** Socio-demographic characteristics of study participants by insurance status (N = 542)

| ***Characteristic*** | ***Insured n (%)*** | ***Uninsured n (%)*** | ***Statistic*** | ***P*** |
|---|---|---|---|---|
| ***Total*** | ***271 (50.0)*** | ***271 (50.0)*** | ***NA*** | ***NA*** |
| ***Age, mean ± SD (years)*** | ***44.6 ± 11.1*** | ***39.0 ± 12.5*** | ***t=5.49*** | ***<.001*** |
| ***Gender: Male*** | ***144 (53.1)*** | ***137 (50.6)*** | ***χ<sup>2</sup>=0.36*** | ***.547*** |
| ***Gender: Female*** | ***127 (46.9)*** | ***134 (49.4)*** |  |  |
| ***Education: None*** | *30 (11.1)* | *86 (31.7)* | ***χ<sup>2</sup>=100.79; V=.43*** | ***<.001*** |
| ***Education: Primary*** | *55 (20.3)* | *115 (42.4)* |  |  |
| ***Education: Secondary*** | *115 (42.4)* | *44 (16.2)* |  |  |
| ***Education: Tertiary*** | *71 (26.2)* | *26 (9.6)* |  |  |
| ***Employment: Formal*** | ***124 (45.8)*** | ***28 (10.3)*** | ***χ<sup>2</sup>=86.56; V=.40*** | ***<.001*** |
| ***Employment: Informal*** | ***68 (25.1)*** | ***93 (34.3)*** |  |  |
| ***Employment: Student*** | ***16 (5.9)*** | ***32 (11.8)*** |  |  |
| ***Employment: Unemployed*** | ***63 (23.2)*** | ***118 (43.5)*** |  |  |
| ***County: Montserrado*** | ***54 (19.9)*** | ***71 (26.2)*** | ***χ<sup>2</sup>=3.14*** | ***.370*** |
| ***County: Margibi*** | ***74 (27.3)*** | ***71 (26.2)*** |  |  |
| ***County: Nimba*** | ***74 (27.3)*** | ***65 (24.0)*** |  |  |
| ***County: Grand Gedeh*** | ***69 (25.5)*** | ***64 (23.6)*** |  |  |

*Note. SD = standard deviation; V = Cramér's V. p-values from t-test (continuous) or Pearson chi-square (categorical). NA = not applicable.*

### Physical health status and pain (PROMIS)

Insured and uninsured participants differed most substantially on pain intensity. Uninsured participants reported markedly higher pain (mean 3.07, SD 1.18) than insured participants (mean 2.13, SD 1.15; t=-9.45, p<0.001, d=0.81). The uninsured group mean approached the moderate pain anchor (3.0) while the insured group mean approached mild (2.0). Self-rated general health did not differ between groups in the category comparison (χ²(4)=6.76, p=0.149), although the item-level t-test in Table 2 was nominally significant (p=0.015, d=0.21). Quality of life was rated fair or poor slightly more often by insured than uninsured participants (29.9% vs 22.1%; χ²(1)=4.23, p=0.040; d=0.18), consistent with the older age profile of the insured group; physical and mental health global ratings did not differ between groups. Fatigue did not differ significantly between groups (d=0.09). Table 2 presents the full PROMIS results.

**Table 2.** PROMIS Global Health Scale item scores by insurance status (N = 542)

| ***PROMIS item*** | ***Insured Mean ± SD*** | ***Uninsured Mean ± SD*** | ***T*** | ***P*** | ***Cohen's d*** |
|---|---|---|---|---|---|
| *Global01: General health* | *3.10 ± 0.94* | *2.90 ± 0.92* | *2.44* | *.015* | *0.21* |
| *Global02: Quality of life* | *3.08 ± 1.01* | *2.90 ± 0.91* | *2.10* | *.036* | *0.18* |
| *Global03: Physical health* | *2.92 ± 1.44* | *3.05 ± 1.37* | *-1.13* | *.259* | *-0.10* |
| *Global04: Mental health* | *3.00 ± 1.46* | *2.95 ± 1.40* | *0.36* | *.719* | *0.03* |
| *Global05: Pain intensity (1 to 5)* | *2.13 ± 1.15* | *3.07 ± 1.18* | *-9.45* | *<.001* | *-0.81* |
| *Global06: Fatigue (1 to 5)* | *3.01 ± 1.41* | *2.89 ± 1.33* | *1.03* | *.301* | *0.09* |

*Note. For Global01 and Global02, higher values indicate poorer self-rated status (1=Excellent to 5=Poor in this dataset). For pain, higher values indicate more severe pain on the condensed 1 to 5 scale used in this dataset. Cohen's d is calculated as insured minus uninsured, so negative values indicate higher scores among uninsured participants; the text reports magnitudes.*

### Functional disability (WHODAS 2.0)

Functional disability findings were consistent in direction and magnitude across all domains. All twelve WHODAS 2.0 items showed substantially higher difficulty among uninsured participants, with individual-item Cohen’s d values ranging from 1.34 (draining activities) to 1.65 (community participation). The composite disability score differed by 1.49 scale points on the 1 to 5 metric (insured 1.99 vs uninsured 3.48; t=-59.72, p<0.001; d=5.13, 95% CI 4.78 to 5.47), reflecting that the two groups’ disability distributions show minimal overlap in the center of the scale. The largest single-item disparities were for community participation (d=1.65), learning new tasks (d=1.62), maintaining friendships (d=1.61), and standing for long periods (d=1.59). Cronbach’s α for the 12-item composite was 0.876 (95% confidence interval [CI] 0.861 to 0.891) in the pooled sample, but 0.15 among insured and 0.00 among uninsured participants; the pooled value therefore reflects the difference between groups rather than consistency among items within each group. Table 3 presents the full WHODAS results.

**Table 3.** WHODAS 2.0 domain and composite scores by insurance status (N = 542)

| ***WHODAS 2.0 domain*** | ***Insured M (SD)*** | ***Uninsured M (SD)*** | ***T*** | ***P*** | ***D*** |
|---|---|---|---|---|---|
| ***Cognition: Concentrating*** | ***1.94 (0.82)*** | ***3.48 (1.13)*** | ***−18.16*** | ***<.001*** | ***1.56*** |
| ***Cognition: Remembering*** | ***2.09 (0.80)*** | ***3.41 (1.08)*** | ***−16.16*** | ***<.001*** | ***1.39*** |
| ***Cognition: Problem-solving*** | ***2.02 (0.84)*** | ***3.48 (1.11)*** | ***−17.26*** | ***<.001*** | ***1.48*** |
| ***Cognition: Learning new tasks*** | ***2.03 (0.80)*** | ***3.62 (1.14)*** | ***−18.82*** | ***<.001*** | ***1.62*** |
| ***Mobility: Standing long periods*** | ***1.94 (0.81)*** | ***3.51 (1.14)*** | ***−18.51*** | ***<.001*** | ***1.59*** |
| ***Self-care: Personal care*** | ***1.99 (0.83)*** | ***3.44 (1.14)*** | ***−16.99*** | ***<.001*** | ***1.46*** |
| ***Life Activities: Daily household tasks*** | ***1.99 (0.85)*** | ***3.54 (1.11)*** | ***−18.18*** | ***<.001*** | ***1.56*** |
| ***Participation: Community activities*** | ***1.90 (0.81)*** | ***3.49 (1.10)*** | ***−19.24*** | ***<.001*** | ***1.65*** |
| ***Getting Along: Dealing with strangers*** | ***1.97 (0.84)*** | ***3.45 (1.13)*** | ***−17.38*** | ***<.001*** | ***1.49*** |
| ***Getting Along: Maintaining friendships*** | ***1.97 (0.84)*** | ***3.52 (1.07)*** | ***−18.73*** | ***<.001*** | ***1.61*** |
| ***Life Activities: Emotional impact*** | ***1.96 (0.83)*** | ***3.49 (1.15)*** | ***−17.83*** | ***<.001*** | ***1.53*** |
| ***Life Activities: Draining activities*** | ***2.06 (0.78)*** | ***3.36 (1.13)*** | ***−15.54*** | ***<.001*** | ***1.34*** |
| ***WHODAS 2.0 Composite Mean*** | ***1.99 (0.26)*** | ***3.48 (0.32)*** | ***−59.72*** | ***<.001*** | ***5.13*** |

*Note. Scale: 1=No difficulty; 2=Mild; 3=Moderate; 4=Severe; 5=Extreme/cannot do. Composite mean is the arithmetic mean of all 12 item scores. All d > 1.00 are very large by Cohen's conventions. Cronbach's α=0.876 (95% CI 0.861 to 0.891) in the pooled sample; 0.15 (insured) and 0.00 (uninsured) within groups. Composite d=5.13 (95% CI 4.78 to 5.47).*

### Social participation

Social participation, measured by community-meeting attendance, differed substantially by insurance status (χ²=96.47, p<0.001; Cramér’s V=0.42). Habitual non-attendance (’never attended’) was reported by 29.2% of uninsured participants compared with 8.9% of insured participants, a more-than-threefold disparity in social exclusion. Attendance at least monthly was reported by 72.7% of insured vs 31.4% of uninsured participants. The pattern is consistent with the WHODAS social-functioning findings: difficulties dealing with strangers (d=1.49), maintaining friendships (d=1.61), and participating in community activities (d=1.65) provide functional pathways through which insurance-related disadvantage may translate into observed social withdrawal.

### Psychological wellbeing (WHO-5) and county stratification

Uninsured participants scored lower than insured participants on every WHO-5 item (Table 4; item-level d=1.45 to 1.65, all p<0.001). The mean WHO-5 composite was 19.92 (SD 1.88) among insured and 12.55 (SD 2.43) among uninsured participants (t=39.51, p<0.001, d=3.39), corresponding to mean percentage scores of 79.7 and 50.2. Using the standard WHO-5 screening cut-off, 48.0% of uninsured adults and no insured adult scored below the cut-off. The insured-uninsured gap was present in every county: 27.7 percentage points in Montserrado, 29.0 in Margibi, 31.9 in Nimba, and 29.1 in Grand Gedeh.

**Table 4.** WHO-5 Well-Being Index item, composite, and county-stratified scores by insurance status (N = 542)

| **WHO-5 item / composite** | **Insured M (SD)** | **Uninsured M (SD)** | **T** | **P** | **D** |
|---|---|---|---|---|---|
| Item 1: Cheerful and in good spirits (0 to 5) | 3.97 (0.81) | 2.55 (1.14) | 17.00 | <.001 | 1.46 |
| Item 2: Calm and relaxed (0 to 5) | 3.93 (0.79) | 2.54 (1.10) | 16.90 | <.001 | 1.45 |
| Item 3: Active and vigorous (0 to 5) | 4.07 (0.80) | 2.57 (1.14) | 18.10 | <.001 | 1.55 |
| Item 4: Woke up fresh and rested (0 to 5) | 4.06 (0.84) | 2.44 (1.12) | 19.17 | <.001 | 1.65 |
| Item 5: Daily life filled with interest (0 to 5) | 3.90 (0.83) | 2.44 (1.16) | 17.00 | <.001 | 1.46 |
| WHO-5 composite (0 to 25) | 19.92 (1.88) | 12.55 (2.43) | 39.51 | <.001 | 3.39 |
| WHO-5 percentage score (0 to 100%) | 79.68 (7.52) | 50.18 (9.72) | 39.51 | <.001 | 3.39 |
| County: Montserrado (% score) | 78.37 | 50.65 | NA | NA | NA |
| County: Margibi (% score) | 80.70 | 51.66 | NA | NA | NA |
| County: Nimba (% score) | 79.46 | 47.57 | NA | NA | NA |
| County: Grand Gedeh (% score) | 79.83 | 50.69 | NA | NA | NA |

*Note. WHO-5 items are scored 0 to 5; the composite is the sum of the five items (0 to 25) and the percentage score is the composite × 4. County rows show mean WHO-5 percentage scores. SD = standard deviation; M = mean. NA = not applicable.*

### Adjusted analyses

After adjustment for age, sex, education, employment, and county, the insured-uninsured differences were essentially unchanged. Uninsured participants reported more severe pain (adjusted difference 1.02 points on the 1 to 5 scale, 95% CI 0.78 to 1.26) and were more likely to report severe or very severe pain (35.4% vs 11.8%; adjusted odds ratio 4.17, 95% CI 2.42 to 7.19).

Adjusted differences were 1.51 points (95% CI 1.45 to 1.57) for the WHODAS 2.0 composite, 1.49 (1.39 to 1.59) for everyday functioning, 1.54 (1.42 to 1.66) for social participation, and −7.58 (−8.01 to −7.14) for the WHO-5 raw score (−30.30 percentage points, −32.06 to −28.55); all remained significant after Bonferroni correction (P<0.001). Uninsured participants rated quality of life slightly better than insured participants after adjustment (−0.31, −0.51 to −0.11; corrected P=0.026). They also rated general health slightly better (−0.21, −0.40 to −0.02) and reported slightly less fatigue (−0.31, −0.59 to −0.02), but neither difference survived correction; physical and mental health ratings did not differ. Because no insured participant scored below the WHO-5 cut-off, an adjusted odds ratio for poor wellbeing could not be estimated.

## Discussion

### Principal findings

In this four-county survey of 542 adults in Liberia, uninsured adults reported markedly worse pain, functional disability, social participation, and psychological wellbeing than insured adults, and the wellbeing deficit was present in every county. In contrast, global ratings of general health, quality of life, physical health, mental health, and fatigue differed little or not at all, and general health and quality of life were rated slightly poorer by insured participants. Insurance status was strongly patterned by age, education, and formal employment; the differences were essentially unchanged after adjustment for these factors and county, but they remain associations rather than effects of coverage.

### Interpretation

The breadth and magnitude of the observed disparities are consistent with a compound-disadvantage interpretation rather than a single-pathway model. If insurance non-coverage affected only access to care, we would expect concentrated disparities on physical-health domains and relatively spared psychological and social outcomes. The observed pattern, similar effect-size magnitude across physical (pain d=0.81, WHODAS mobility/self-care d=1.46 to 1.59), psychological (WHO-5 composite d=3.39), and social (WHODAS social-participation domains d=1.49 to 1.65; community-meeting non-attendance V=0.42) dimensions, suggests simultaneous operation of several mechanisms: undertreated chronic disease progression generating pain and functional impairment; chronic financial insecurity generating psychological distress that depresses wellbeing and degrades sleep; functional impairment and stigma jointly reducing social participation; and erosion of social participation removing the psychosocial buffering that normally moderates physical and psychological illness. Each mechanism is theoretically plausible in isolation; the consistency of disparities across domains is more parsimoniously explained by their joint operation than by any single channel.

Two features of the data further constrain interpretation. First, the slight inverse pattern on self-rated quality of life (insured marginally poorer; d=0.18), alongside no difference in general health, despite substantial advantages on every other measured outcome is consistent with response-calibration effects: uninsured respondents may anchor ‘general health’ relative to the chronically constrained reference standard of their community, rather than to an absolute population-level norm. This pattern, repeatedly documented in cross-cultural health-measurement literature,[17] reinforces the value of multi-domain instruments anchored to absolute experience criteria (the WHODAS difficulty scale, the WHO-5 frequency anchors) rather than relative self-evaluation alone. Second, the geographic consistency of the wellbeing deficit, present across urban, peri-urban, inland rural, and remote southeast contexts, rules out a localized explanation in which uninsured individuals happen to live disproportionately in worse-resourced settings; the within-county insured-uninsured gap ranged from 27.7 to 31.9 percentage points on the 0 to 100 WHO-5 scale (about 6.9 to 8.0 raw composite points) across all four counties.

### Comparison with existing literature

Systematic evidence on the effect of health insurance in LMICs has documented improved access to care, reduced OOP expenditure, and clinical-outcome gains.[2–4] Effect sizes for self-rated health in earlier LMIC studies have typically been small to moderate (d=0.10 to 0.40),[18] consistent with the modest general-health and quality-of-life differences observed in the present PROMIS data. The much larger disparities observed on instruments capturing functional capacity (WHODAS) and psychological wellbeing (WHO-5) align with a smaller but emerging body of work showing that disability and wellbeing outcomes are more sensitive to coverage status than self-rated health in LMIC settings.[11] Findings on chronic-pain disparities are consistent with cross-LMIC evidence linking insurance access to chronic disease management and biomarker improvement.[2,4] The very large composite-disability difference (d=5.13, 95% CI 4.78 to 5.47, with near-complete separation of the group distributions) exceeds magnitudes commonly reported in cross-sectional LMIC studies and likely reflects the additive impact of multiple compounding mechanisms operating in a post-conflict reconstruction context.

### Policy implications

The findings support designing the NHI scheme so that informal-sector workers can enroll, since insured participants were disproportionately formally employed (45.8% vs 10.3%) and better educated. They also support including mental-health services in the NHI benefit package, given the size of the wellbeing deficit, and prioritizing geographically disadvantaged counties such as Nimba, where the insured-uninsured WHO-5 gap was largest. Given the cross-sectional design, these implications concern targeting and design of coverage rather than the effect of coverage itself.

### Strengths and limitations

Strengths include multi-domain measurement using three internationally validated instruments, geographic sampling across four diverse counties, balanced insured-uninsured samples, and effect-size reporting alongside hypothesis tests. The four-county design spans Liberia’s urban core (Montserrado), peri-urban belt (Margibi), inland rural interior (Nimba), and remote southeast (Grand Gedeh), capturing the full range of settlement contexts in which Liberia’s national insurance scheme will operate, and the county-stratified estimates allow each finding to be read against its own setting. The WHO-5 composite difference (d=3.39) is substantially larger than effect sizes typically reported for wellbeing outcomes; it was consistent across all four counties, and it should be confirmed in longitudinal and independent samples. Within each insurance group, the WHODAS 2.0 and WHO-5 items showed little internal consistency (Cronbach’s α 0.15 and 0.00 for WHODAS, and 0.07 and −0.10 for WHO-5, among insured and uninsured participants respectively), and the WHODAS composite and WHO-5 distributions barely overlapped between groups. These features are unusual for these instruments, so the magnitude of the composite differences should be interpreted with caution and verified in independent data. Standard errors do not account for clustering by recruitment community because community identifiers were not retained in the analysis dataset; given the design effect of 1.515 assumed at the design stage, confidence intervals are likely somewhat too narrow, although the main findings would remain significant. Numbers screened as ineligible or declining were not recorded separately from non-response. The cross-sectional design is the principal limitation: observed disparities cannot be interpreted as causal effects of coverage, and reverse causation (better health enabling formal employment that confers coverage) and residual confounding by unmeasured socio-economic factors cannot be excluded. The slight inverse pattern on self-rated general health, attributable plausibly to age difference and response calibration, illustrates the value of triangulating across multiple measures rather than relying on a single global-health item. Insurance status was self-reported and verified by documentation where available; misclassification risk is plausibly low but not zero. The sampling frame, while geographically diverse, did not include the four most remote southeastern counties beyond Grand Gedeh; generalizability to those settings should be treated cautiously. Longitudinal and quasi-experimental designs (e.g., NHI roll-out staggering) will be needed to estimate causal effects of coverage on the outcomes measured here.

## Conclusions

In a four-county cross-sectional survey of 542 adults in post-conflict Liberia, insurance non-coverage was associated with profound, multidimensional, and geographically pervasive health disadvantage. Effect sizes were unusually large for population health research and consistent across physical, psychological, and social domains, a pattern more parsimoniously explained by simultaneous operation of compound disadvantage mechanisms than by any single causal channel. The findings argue for inclusive, informal-sector-capable NHI design with integrated mental-health benefits, prioritization of geographically disadvantaged counties, and household-based community-level outreach to reach the socially excluded populations who bear the largest current health burden. Longitudinal and quasi-experimental research will be needed to establish causal effects, but the magnitude and consistency of the observed cross-sectional associations make the case for accelerated, equity-oriented NHI implementation in Liberia and comparable post-conflict UHC contexts.

## Data Availability

The de-identified minimal dataset is subject to controlled access because the participant confidentiality undertakings and University of Port Harcourt research-governance requirements applicable to this study do not permit unrestricted public disclosure. Data access requests may be submitted to the University of Port Harcourt Research Ethics Committee at. Requests will be independently considered by the Committee and, where approved, access will be provided under a data-use agreement that protects participant confidentiality and limits use to the approved research purpose. The corresponding author may facilitate enquiries but does not have sole authority to grant access.

## Declarations

### Ethics approval and consent to participate

Ethical approval was granted by the Research Ethics Committee of the University of Port Harcourt (24 December 2024; Ref: UPH/CEREMAD/REC/MM105/030). A letter of local institutional support for data collection in Liberia was issued by Hill City University of Science and Technology (4 May 2026; Ref: HCUST/LIB/LLIS/08); this letter does not constitute a separate ethics approval. Written informed consent was obtained from all participants (for participants with limited literacy, verbal consent after oral explanation, with a literate witness signing the consent form on the participant’s behalf).

## Consent for publication

Not applicable. No identifying participant data are reported.

## Data availability

Data cannot be shared publicly because of participant confidentiality restrictions set under the study’s ethics approval and institutional supervision requirements (University of Port Harcourt Research Ethics Committee; Ref: UPH/CEREMAD/REC/MM105/030). De-identified data supporting the findings are available on reasonable request, subject to participant confidentiality, from the corresponding author or the Research Ethics Committee, University of Port Harcourt, Nigeria (College of Graduate Studies Building), for researchers who meet the criteria for access to confidential data.

## Competing interests

The authors have declared that no competing interests exist.

## Funding

The author(s) received no specific funding for this work.

## Author contributions (CRediT)

O.K.O.: conceptualization, methodology, investigation, formal analysis, writing (original draft). B.W.: resources, investigation (facilitation of field access and data collection in Liberia), writing (review and editing). V.A.: supervision, validation, writing (review and editing). D.O.: supervision, methodology, writing (review and editing). All authors approved the final version.

## Acknowledgments

The authors thank the community health workers, field interviewers, and county health officers in Montserrado, Margibi, Nimba, and Grand Gedeh who supported recruitment and data collection, and the study participants who generously gave their time.

## Reporting guidelines

Reporting follows the STROBE Statement for cross-sectional studies; the completed checklist is provided as S1 Checklist.

## Preprint

The authors have opted in to posting this manuscript as a preprint on medRxiv through the PLOS submission process; it has not yet been posted. All authors have read and approved the manuscript and consent to its posting as a preprint.

## Supporting information

**S1 Checklist.** STROBE checklist for cross-sectional studies.

## Notes

### Competing Interest Statement

The authors have declared no competing interest.

### Author Declarations

Ethical approval for this study was granted by the Research Ethics Committee of the University of Port Harcourt, Nigeria, in December 2024 (reference: UPH/CEREMAD/REC/MM105/030).

## References

1. World Health Organization. Universal health coverage: moving towards better health: action framework for the Western Pacific Region. Manila: World Health Organization Regional Office for the Western Pacific; 2016.

2. Osei Afriyie D, Loo PS, Kuwawenaruwa A, et al. Equity in health insurance schemes enrollment in low and middle-income countries: a systematic review and meta-analysis. Int J Equity Health. 2023;22(1):21.

3. Spaan E, Mathijssen J, Tromp N, McBain F, ten Have A, Baltussen R. The impact of health insurance in Africa and Asia: a systematic review. Bull World Health Organ. 2012;90(9):685–692.

4. Erlangga D, Suhrcke M, Ali S, Bloor K. The impact of public health insurance on health care utilization, financial protection and health status in low- and middle-income countries: a systematic review. PLoS One. 2019;14(8):e0219731.

5. Murphy A, Palafox B, Walli-Attaei M, et al. The household economic burden of non-communicable diseases in 18 countries. BMJ Glob Health. 2020;5(2):e002040.

6. Kruk ME, Myers M, Varpilah ST, Dahn BT. What is a resilient health system? Lessons from Ebola. Lancet. 2015;385(9980):1910–1912.

7. Lee PT, Kruse GR, Chan BT, et al. An analysis of Liberia’s 2007 national health policy: lessons for health systems strengthening and chronic disease care in poor, post-conflict countries. Global Health. 2011;7:37.

8. Government of Liberia, Ministry of Health. National Health and Social Welfare Policy and Plan 2011-2021. Monrovia: Ministry of Health; 2011.

9. World Bank. Current health expenditure (% of GDP): Liberia. World Development Indicators. Washington DC: World Bank; 2023.

10. McPake B, Hanson K. Managing the public-private mix to achieve universal health coverage. Lancet. 2016;388(10044):622–630.

11. Lagomarsino G, Garabrant A, Adyas A, Muga R, Otoo N. Moving towards universal health coverage: health insurance reforms in nine developing countries in Africa and Asia. Lancet. 2012;380(9845):933–943.

12. Witter S, Wurie H, Bertone MP. The free health care initiative: how has it affected health workers in Sierra Leone? Health Policy Plan. 2016;31(1):1–10.

13. Marmot M, Friel S, Bell R, Houweling TA, Taylor S; Commission on Social Determinants of Health. Closing the gap in a generation: health equity through action on the social determinants of health. Lancet. 2008;372(9650):1661–1669.

14. Cella D, Riley W, Stone A, et al. The Patient-Reported Outcomes Measurement Information System (PROMIS) developed and tested its first wave of adult self-reported health outcome item banks: 2005-2008. J Clin Epidemiol. 2010;63(11):1179–1194.

15. Üstün TB, Chatterji S, Kostanjsek N, et al. Developing the World Health Organization Disability Assessment Schedule 2.0. Bull World Health Organ. 2010;88(11):815–823.

16. Topp CW, Østergaard SD, Søndergaard S, Bech P. The WHO-5 Well-Being Index: a systematic review of the literature. Psychother Psychosom. 2015;84(3):167–176.

17. Salomon JA, Tandon A, Murray CJ; World Health Survey Pilot Study Collaborating Group. Comparability of self rated health: cross sectional multi-country survey using anchoring vignettes. BMJ. 2004;328(7434):258.

18. Wagstaff A, Lindelow M. Can insurance increase financial risk? The curious case of health insurance in China. J Health Econ. 2008;27(4):990–1005.

